# Beyond amyloid positivity: validation of published plasma p-tau217 cut-offs and the residual of p-tau217 relative to amyloid PET in a real-world memory clinic cohort

**DOI:** 10.64898/2026.12.09.26370105

**Authors:** Takashi Kudo, Aya Okuda, Kanata Noguchi, Maiko T. Uemura, Kayo Takeda, Yuhei Okura, Yoshiyuki Nishio, Shunsuke Sato, Akira Kudo, Hideki Kanemoto, Kazumi Suzuki, Ayumi Otsuka, Shingo Ishihara, Masaru Yamazaki, Sakuya Ogura, Asami Miyatake, Haruka Kaneko, Kiriko Higashi, Takuya Nakazawa, Akira Kushida, Takahiko Tokuda

## Abstract

**Background:** Plasma p-tau217 was approved in Japan in November 2026 as an in vitro diagnostic to aid assessment of brain amyloid pathology, and how to use it in routine practice is now a practical question. It is unclear whether published two-cutoff schemes hold in Japanese clinical practice, and what the wide variation in p-tau217 at similar amyloid levels means — in particular, whether it reflects how far amyloid pathology has progressed towards tau pathology.

**Methods:** In consecutive memory clinic patients evaluated for anti-amyloid therapy, we measured plasma p-tau217 (Lumipulse®) and amyloid PET (visual read and Centiloid). Two published two-cutoff schemes (Palmqvist et al. 2025; Ishiguro et al. 2026) were applied without re-estimation. We also defined the residual as the difference between measured p-tau217 and the value expected from Centiloid, and explored its association with cognitive change approximately 1 year after starting anti-amyloid therapy.

**Results:** Of 83 enrolled patients, 78 were analysed. Against visual read (n = 77), the AUC was 0.945, and both two-cutoff schemes achieved 93–95% accuracy outside the intermediate zone. The Palmqvist scheme left 8% intermediate with two missed positives; the Ishiguro scheme left 18% intermediate with none missed. Among 53 amyloid-positive patients, p-tau217 was essentially uncorrelated with Centiloid (ρ 0.21) and did not differ by APOE ε4 status. In 11 treated patients, baseline Centiloid was not associated with 1-year cognitive change, whereas the baseline residual correlated with ΔMMSE (r −0.90; r −0.78 after excluding the most influential case); the association with ΔADAS-Cog was in the same direction but not robust to exclusion of that case. After amyloid removal, p-tau217 remained at or above 0.22 pg/mL in five of six patients.

**Conclusions:** Published p-tau217 two-cutoff schemes performed well in Japanese clinical practice; the choice between them is a trade-off between fewer intermediate results and no missed cases. The component of p-tau217 not explained by amyloid burden (the residual) may reflect the transition from amyloid to tau pathology and may be associated with cognitive trajectories during anti-amyloid therapy. Validation in larger cohorts including tau PET is needed.

## 1. Introduction

With the introduction of lecanemab and donanemab, confirmation of amyloid pathology has become a prerequisite for treating Alzheimer’s disease (AD). Amyloid PET and cerebrospinal fluid (CSF) testing are limited by equipment, cost and invasiveness, and this capacity constraint contributes to waiting times for treatment.

Plasma p-tau217 has shown high agreement with amyloid PET and CSF in research cohorts [1,2]. Comparable performance has been reported for the Lumipulse assay in memory clinic populations [3–5]. To reduce misclassification, a two-cutoff approach with an intermediate zone is recommended [6,7]. Palmqvist et al. proposed Lumipulse cut-offs in European cohorts [8], and Ishiguro et al. proposed cut-offs in Japanese memory clinics [9]. On 11 November 2026, plasma p-tau217 was approved in Japan as an in vitro diagnostic to aid assessment of brain amyloid-β accumulation [10].

Cut-offs, however, depend on the age and prevalence of the population in which they were derived. No study has applied the European and the Japanese cut-offs to the same patients in an independent Japanese clinical population.

In addition, p-tau217 varies widely among individuals with similar amyloid burden, and its correlation with Centiloid is weak among amyloid-positive individuals [11,12]. In the 2024 revised Alzheimer’s Association criteria, p-tau217 is classified as a Core 1 (T1) biomarker that changes early in step with amyloid pathology [13]. On the other hand, p-tau217 is also thought to mediate the process by which amyloid drives the spread of tau pathology [11]. If so, the part of p-tau217 not explained by amyloid burden should reflect how far the transition from amyloid to tau pathology has progressed, and a residual of p-tau217 relative to amyloid PET has been reported to be associated with tau PET [14]. Whether this component is related to cognitive trajectories during anti-amyloid therapy, however, is unknown.

This study had two aims. First, to validate published two-cutoff schemes by applying them without modification to consecutive patients in routine practice. Second, to define the difference between measured p-tau217 and the value expected from Centiloid (the residual; an amyloid-adjusted p-tau217) as a candidate index of the transition from amyloid to tau pathology, and to explore its distribution and its relationship with cognitive trajectories during anti-amyloid therapy.

## 2. Methods

### 2.1 Participants

We enrolled 83 consecutive patients who attended the memory clinic of the Center for Treatment and Prevention of Dementia, Iseikai International General Hospital, and underwent evaluation of eligibility for anti-amyloid therapy between 3 July 2024 and 30 July 2026 (dates of plasma sampling). The end date was the point at which plasma p-tau217 measurement had been completed for all enrolled patients. Five patients were excluded: no amyloid PET (n = 2), severe renal impairment (eGFR < 15 mL/min/1.73 m²; n = 1), previous participation in a clinical trial (n = 1), and imaging findings indicating a non-AD condition (n = 1). The remaining 78 patients were analysed (Figure 1).

**Figure 1.**
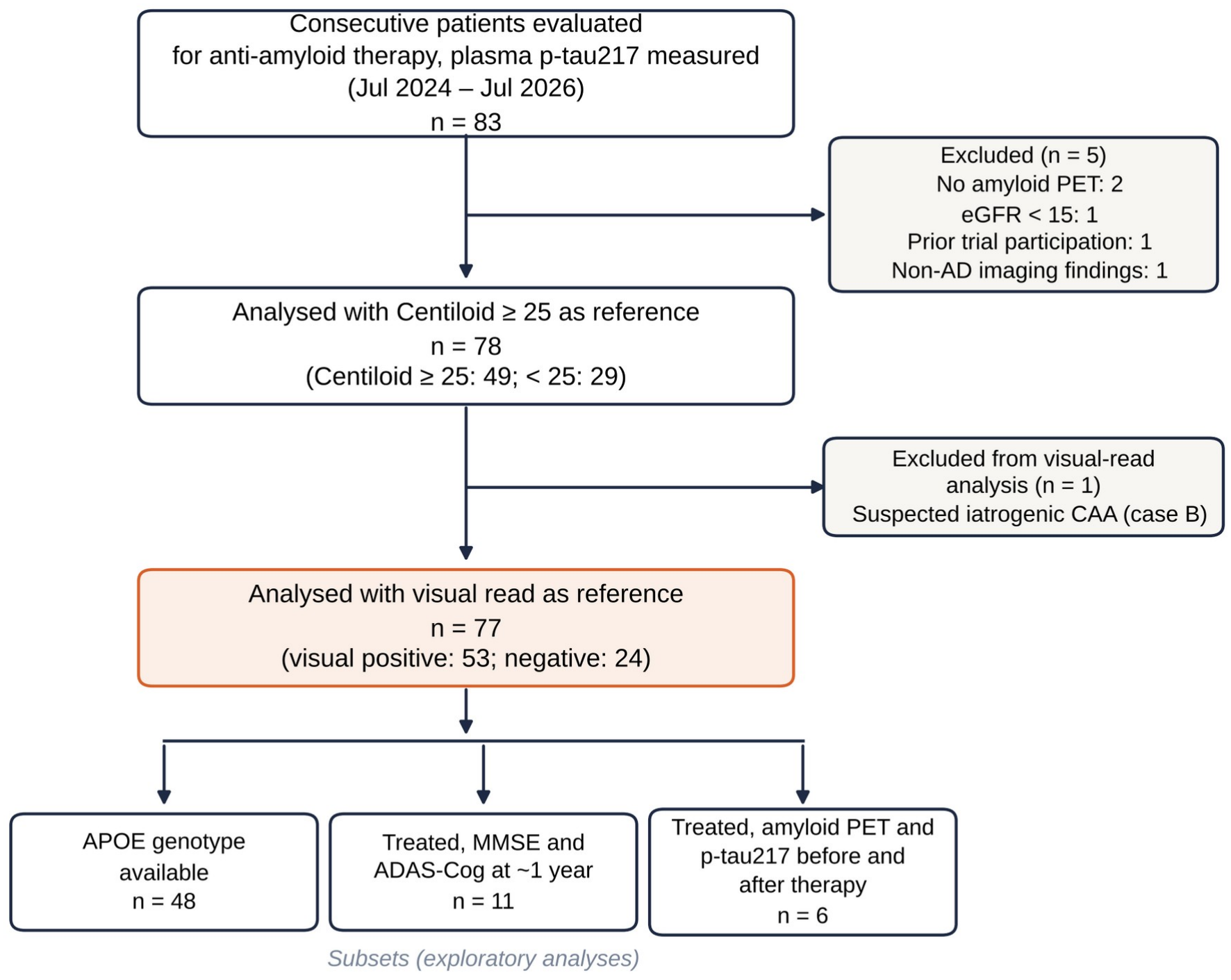
Study flow. Consecutive patients evaluated for anti-amyloid therapy at a memory clinic were enrolled. After exclusions, 78 participants were analysed with Centiloid ≥ 25 as the reference, and 77 with visual read as the reference after excluding one participant with suspected iatrogenic cerebral amyloid angiopathy (CAA; case B). Subsets used for exploratory analyses are shown at the bottom.

For analyses using visual read as the reference, 77 patients were included after excluding one patient with suspected iatrogenic cerebral amyloid angiopathy (CAA), a post hoc decision (see Section 3.2).

### 2.2 Plasma p-tau217

Plasma p-tau217 was measured in-house on a LUMIPULSE® G600II (Fujirebio). Blood was collected after fasting for at least 4 hours into 5 mL tubes containing EDTA-2Na (granules). Tubes were kept at room temperature and centrifuged at 3000 rpm for 5 minutes within 3 hours of collection (in most cases immediately); plasma was stored at −80°C until analysis. All samples were measured within 6 months of collection. Measurements were made with research-use reagents before regulatory approval.

### 2.3 Amyloid PET

Amyloid PET was performed with [^18^F]flutemetamol (Vizamyl, Nihon Medi-Physics) on a PET/CT scanner (Biograph Vision 600, Siemens Healthineers at our hospital). After intravenous injection of 185 MBq, images were acquired for 20 minutes starting 90 minutes after injection. Seventy-five patients were scanned at our hospital and three at Osaka University Hospital; all scans were read at our hospital. Positivity was determined by visual read by a physician certified in amyloid PET interpretation, blinded to plasma results. Quantitative values were converted to Centiloid using VIZCalc. Blood sampling and PET were performed on the same day in 62 of 78 patients. In the other 16, the median interval was 37.5 days (range: PET 115 days before to 54 days after blood sampling; > 90 days in two patients).

### 2.4 Diagnostic performance

Two reference standards were used: (1) Centiloid ≥ 25 (n = 78) and (2) a positive visual read (n = 77). The area under the receiver operating characteristic curve (AUC) was calculated.

As published two-cutoff schemes, we applied 0.22/0.34 pg/mL from Palmqvist et al. [8] and 0.134/0.247 pg/mL from Ishiguro et al. [9] without re-estimation. Values below the lower cut-off were classified as negative, values at or above the upper cut-off as positive, and values in between as intermediate. We calculated the proportion of intermediate results and, outside the intermediate zone, sensitivity, specificity, positive predictive value (PPV), negative predictive value (NPV) and accuracy.

The proportion of PET scans that could be avoided was estimated under two scenarios: (1) current practice, in which only negative results avoid PET because positive results are confirmed by PET or CSF before treatment; and (2) a future scenario, in which treatment eligibility can be confirmed by blood and all patients outside the intermediate zone avoid PET.

### 2.5 Definition of the residual

Using the first 54 patients enrolled in this cohort (all of whom are included in the present analysis), we obtained a regression equation of p-tau217 on Centiloid. The residual was defined as the difference between measured p-tau217 and the value expected from this equation:

Residual = p-tau217_observed_ − (0.0052 × Centiloid + 0.2755)

A positive residual indicates that p-tau217 is higher than expected for the amyloid burden.

### 2.6 APOE

In patients with known APOE genotype, we compared p-tau217 between ε4 carriers and non-carriers and compared correlations with Centiloid.

### 2.7 Response to anti-amyloid therapy (exploratory analysis)

We included 11 patients treated with anti-amyloid antibodies who had MMSE and ADAS-Cog at baseline and approximately 1 year (lecanemab, n = 10; donanemab, n = 1; median baseline MMSE 24, range 22–30). Correlations of baseline Centiloid, residual and raw p-tau217 with ΔMMSE and ΔADAS-Cog were examined. As sensitivity analyses, we calculated Spearman’s ρ, recalculated Pearson’s r after excluding each patient in turn (leave-one-out), and after excluding the most influential case (case C). In six patients with both PET and p-tau217 before and after treatment (lecanemab, n = 5; donanemab, n = 1), the percentage decrease in p-tau217 was calculated.

### 2.8 Statistics

The 95% confidence interval (CI) of the AUC was calculated by the DeLong method, CIs for proportions by the Wilson method, and CIs for correlation coefficients by Fisher’s z transformation. Correlations were assessed with Spearman’s ρ and Pearson’s r, and group comparisons with the Mann–Whitney U test (continuous variables) and Fisher’s exact test (proportions). Two-sided p < 0.05 was considered significant. Analyses were performed in Python 3.13 (SciPy 1.18, scikit-learn 1.9, NumPy 2.5). A generative AI system (Claude, Anthropic) was used to write and run the analysis code; all results were verified by the authors against the source data.

The study is reported in accordance with STARD 2015.

## 3. Results

### 3.1 Participant characteristics

In the 77 patients analysed against visual read, the median age was 78 years (interquartile range [IQR] 73–83), 53 (69%) were women, and the median MMSE was 25 (IQR 22–27) (Table 1). Most patients were referred because they wished to be considered for anti-amyloid therapy; clinical severity is summarised by MMSE. Fifty-three of 77 (69%) were amyloid positive on visual read. Compared with visual-read negative patients, positive patients had lower MMSE (median 24 vs 27, p = 0.008) and a higher frequency of APOE ε4 carriers (59% vs 9%, p = 0.005), both differences expected from the presence of amyloid pathology. Age, sex and eGFR did not differ.

**Table 1.**
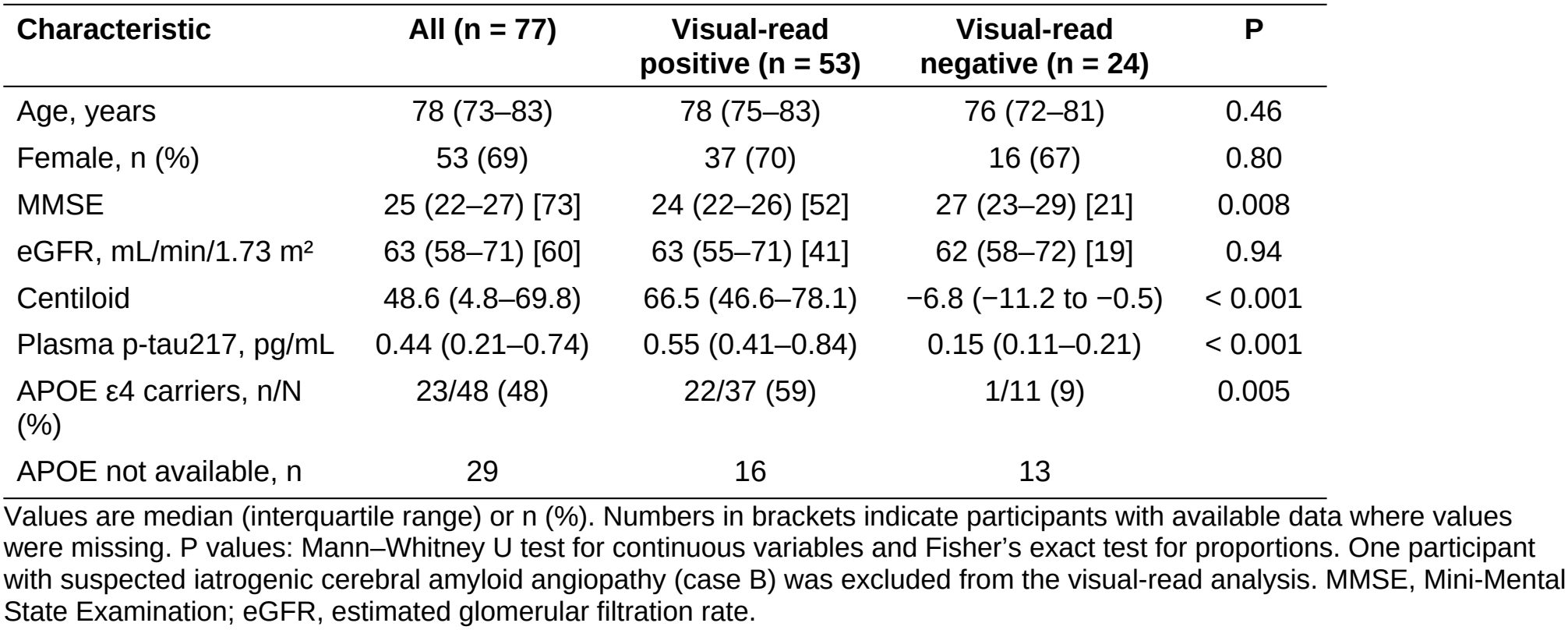
Participant characteristics by amyloid PET visual read (n = 77).

### 3.2 Diagnostic performance against Centiloid ≥ 25, and discordant cases

Against Centiloid ≥ 25 (n = 78), the AUC was 0.93 (95% CI 0.86–1.00); at a cut-off of 0.330 pg/mL, sensitivity was 92% (45/49; 81–97%) and specificity 86% (25/29; 69–95%) (Figure 2). Classification by p-tau217 and Centiloid was discordant in eight patients.

**Figure 2.**
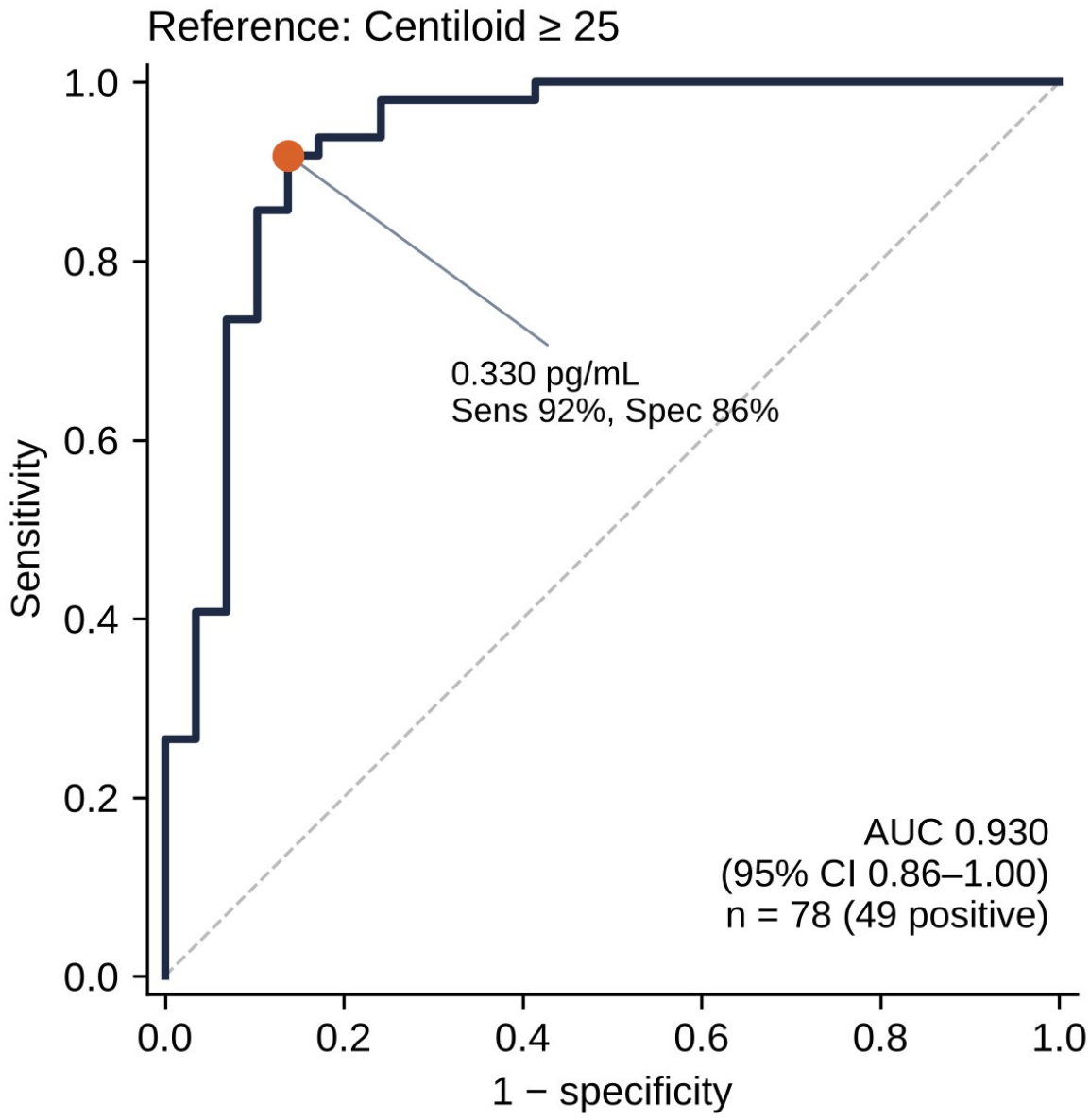
Diagnostic performance of plasma p-tau217 with Centiloid ≥ 25 as the reference (n = 78). Receiver operating characteristic curve. The orange dot indicates the Youden-optimal cut-off (0.330 pg/mL). The 95% confidence interval of the area under the curve (AUC) was calculated by the DeLong method.

These included two cases that prompted us to reconsider the reference standard (Figure 3). Case A, a patient in their 80s, had a Centiloid of 4.8, in the negative range, but a positive visual read and a high p-tau217 of 0.84 pg/mL. Case B, a patient in their 40s with suspected iatrogenic CAA, had a Centiloid of 39.7, in the positive range, but a p-tau217 of 0.25 pg/mL, well below the value expected from its Centiloid (residual −0.23 pg/mL); this value lies in the intermediate zone of the Palmqvist scheme and just above the upper cut-off of the Ishiguro scheme (0.247 pg/mL). Because the amyloid signal was considered predominantly vascular and not to reflect parenchymal AD pathology, case B was excluded from subsequent analyses. This exclusion was decided post hoc; including case B did not change the AUC against visual read (0.944 or 0.945, whether case B was classified as positive or negative).

**Figure 3.**
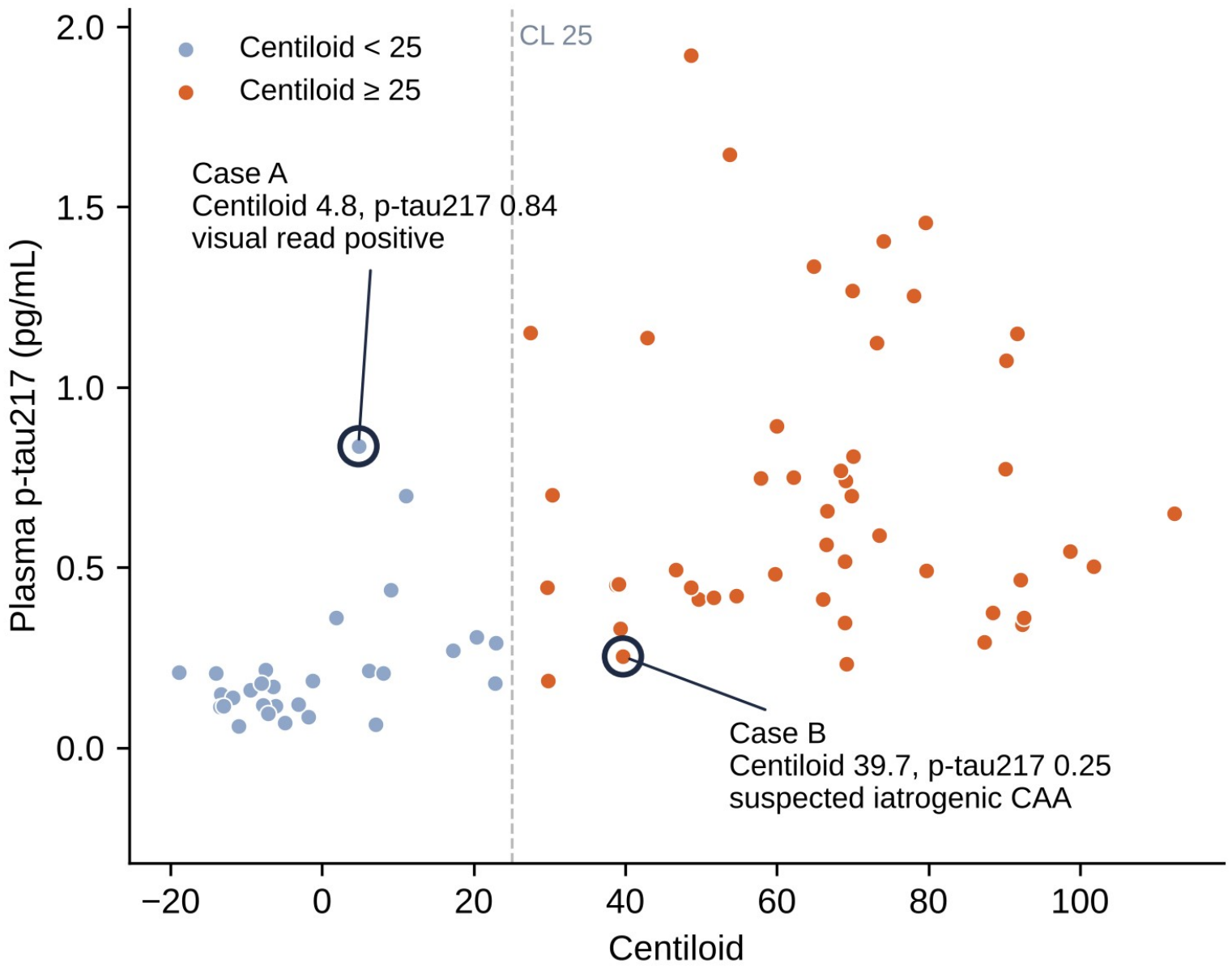
Two cases discordant between Centiloid and plasma p-tau217. Case A had a Centiloid value in the negative range but a positive visual read and high p-tau217. Case B had a Centiloid value in the positive range but p-tau217 well below the value expected from its Centiloid (0.25 pg/mL; intermediate by the Palmqvist scheme and just above the Ishiguro upper cut-off) and was suspected of iatrogenic CAA; this case was excluded from subsequent analyses. The dashed line indicates Centiloid 25.

### 3.3 Diagnostic performance against visual read

Against visual read (n = 77), the AUC was 0.945 (95% CI 0.89–1.00) (Figure 4). At the cut-off of 0.330 pg/mL, sensitivity fell to 87% (specificity 88%), because five early cases with Centiloid < 25 but a positive visual read were added to the positive group.

**Figure 4.**
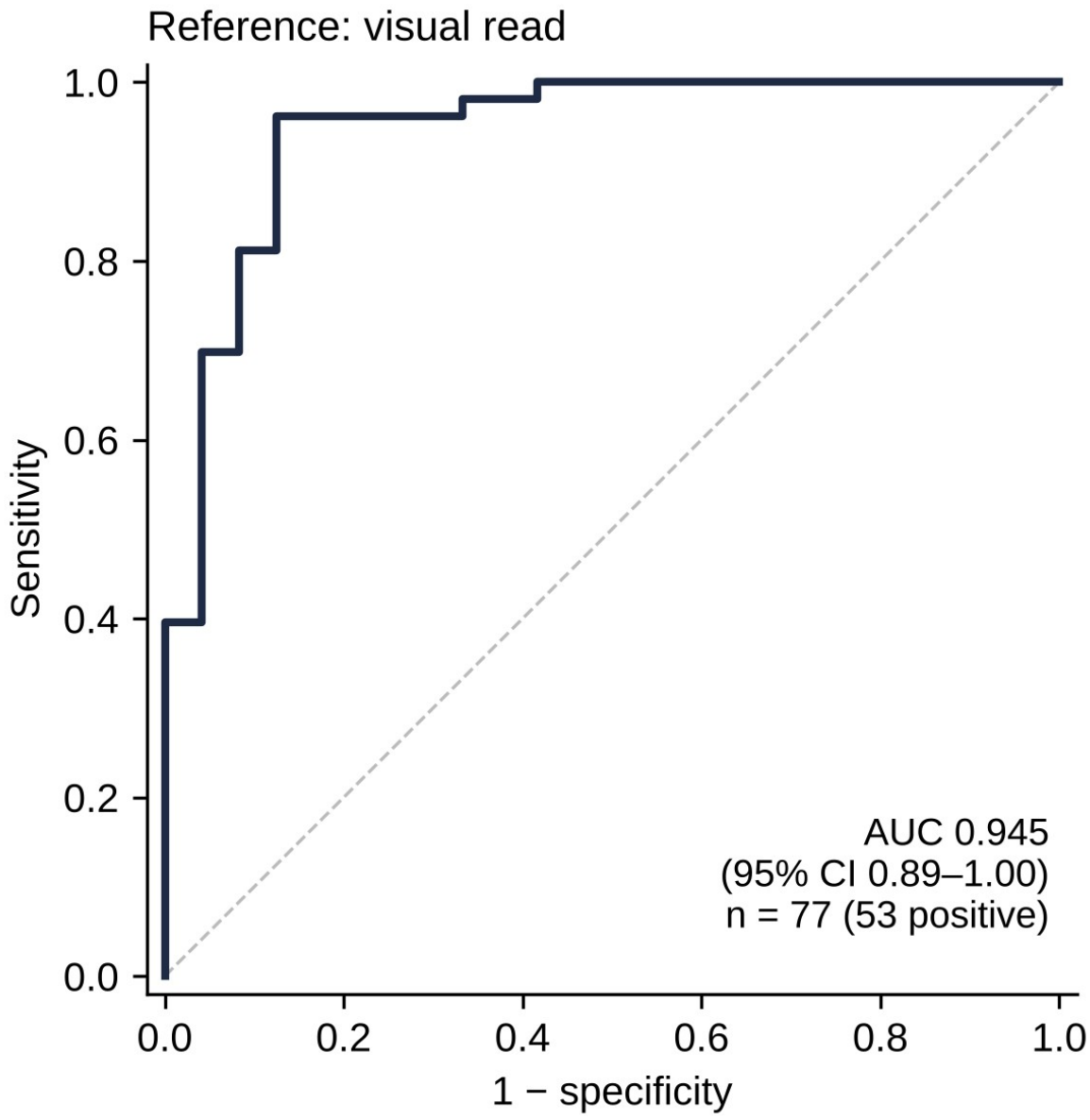
Diagnostic performance of plasma p-tau217 with visual read as the reference (n = 77). Receiver operating characteristic curve. The 95% confidence interval of the AUC was calculated by the DeLong method.

### 3.4 External validation of published two-cutoff schemes

Both published two-cutoff schemes achieved 93–95% accuracy outside the intermediate zone (Table 2, Figure 5). With the Palmqvist scheme, 8% of results were intermediate (95% CI 4– 16%); sensitivity was 96% (86–99%), specificity 88% (69–96%), PPV 94% (83–98%), NPV 91% (73–98%) and accuracy 93% (85–97%). With the Ishiguro scheme, 18% were intermediate (11– 28%); sensitivity was 100% (93–100%), specificity 77% (50–92%), PPV 94% (85–98%), NPV 100% (72–100%) and accuracy 95% (87–98%).

**Figure 5.**
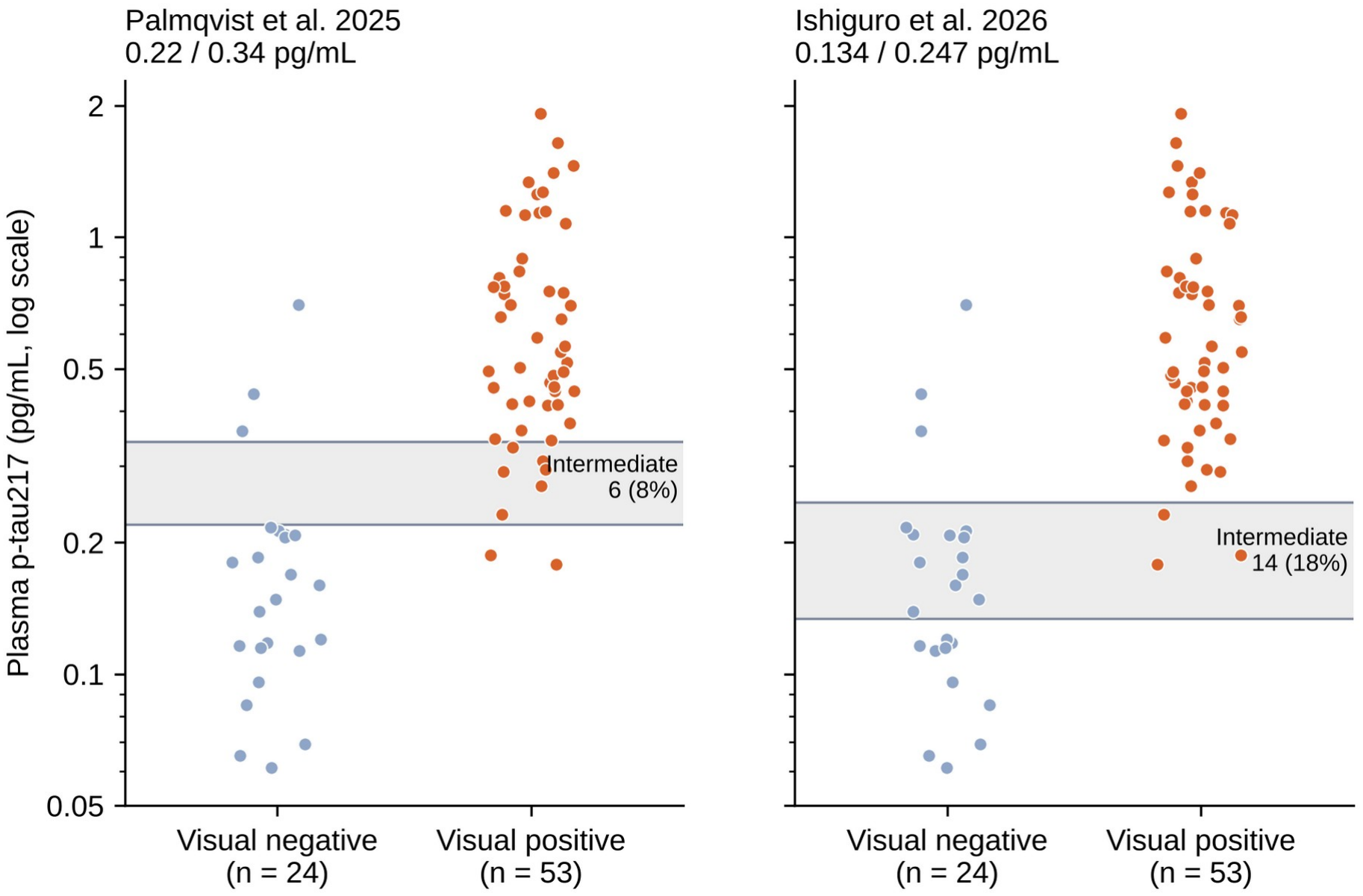
Application of published two-cutoff schemes. Plasma p-tau217 (log scale) by visual read. The shaded band indicates the intermediate zone of each scheme (left, Palmqvist et al. 2025: 0.22–0.34 pg/mL; right, Ishiguro et al. 2026: 0.134–0.247 pg/mL). Cut-offs were applied as published, without re-estimation in this cohort.

**Table 2.** Performance of published plasma p-tau217 two-cutoff schemes applied without re-estimation (reference: visual read, n = 77).

|  | **Palmqvist et al. 2025** | **Ishiguro et al. 2026** |
|---|---|---|
| Lower / upper cut-off, pg/mL | 0.22 / 0.34 | 0.134 / 0.247 |
| Negative, n (%) | 23 (30) | 10 (13) |
| Visual-read positive among negatives | 2 | 0 |
| Intermediate, n (%) [95% CI] | 6 (8) [4–16] | 14 (18) [11–28] |
| Positive, n (%) | 48 (62) | 53 (69) |
| Visual-read negative among positives | 3 | 3 |
| Sensitivity, % (95% CI)* | 96 (86–99) | 100 (93–100) |
| Specificity, % (95% CI)* | 88 (69–96) | 77 (50–92) |
| PPV, % (95% CI)* | 94 (83–98) | 94 (85–98) |
| NPV, % (95% CI)* | 91 (73–98) | 100 (72–100) |
| Accuracy, n/N, % (95% CI)* | 66/71, 93 (85–97) | 60/63, 95 (87–98) |
| PET avoided, current / future scenario† | 30% / 92% | 13% / 82% |

\*Calculated outside the intermediate zone. †Current: only participants classified as negative avoid PET, because positive results are confirmed before treatment; future: all participants outside the intermediate zone avoid PET. 95% confidence intervals by the Wilson method. PPV, positive predictive value; NPV, negative predictive value.

The Palmqvist scheme produced fewer intermediate results, but its negative group included two visual-read positive patients (Centiloid 23 and 30). The Ishiguro scheme missed no positives, but the intermediate group increased to 14 patients, 11 of whom were visual-read negative. The three visual-read negative patients classified as positive were the same under both schemes.

### 3.5 Relationship between Centiloid and p-tau217

Across all 77 patients, Centiloid and p-tau217 were moderately correlated (Spearman ρ 0.67, 95% CI 0.52–0.78, p < 0.001; Pearson r 0.54) (Figure 6). Among the 53 visual-read positive patients, however, the correlation was not significant (ρ 0.21, 95% CI −0.06 to 0.45). Even within Centiloid 60–80, p-tau217 ranged about six-fold, from 0.23 to 1.46 pg/mL. Results were almost identical when case B was included (n = 78; ρ 0.68, r 0.54). The residual was not associated with eGFR (n = 60; ρ −0.20, p = 0.12).

**Figure 6.**
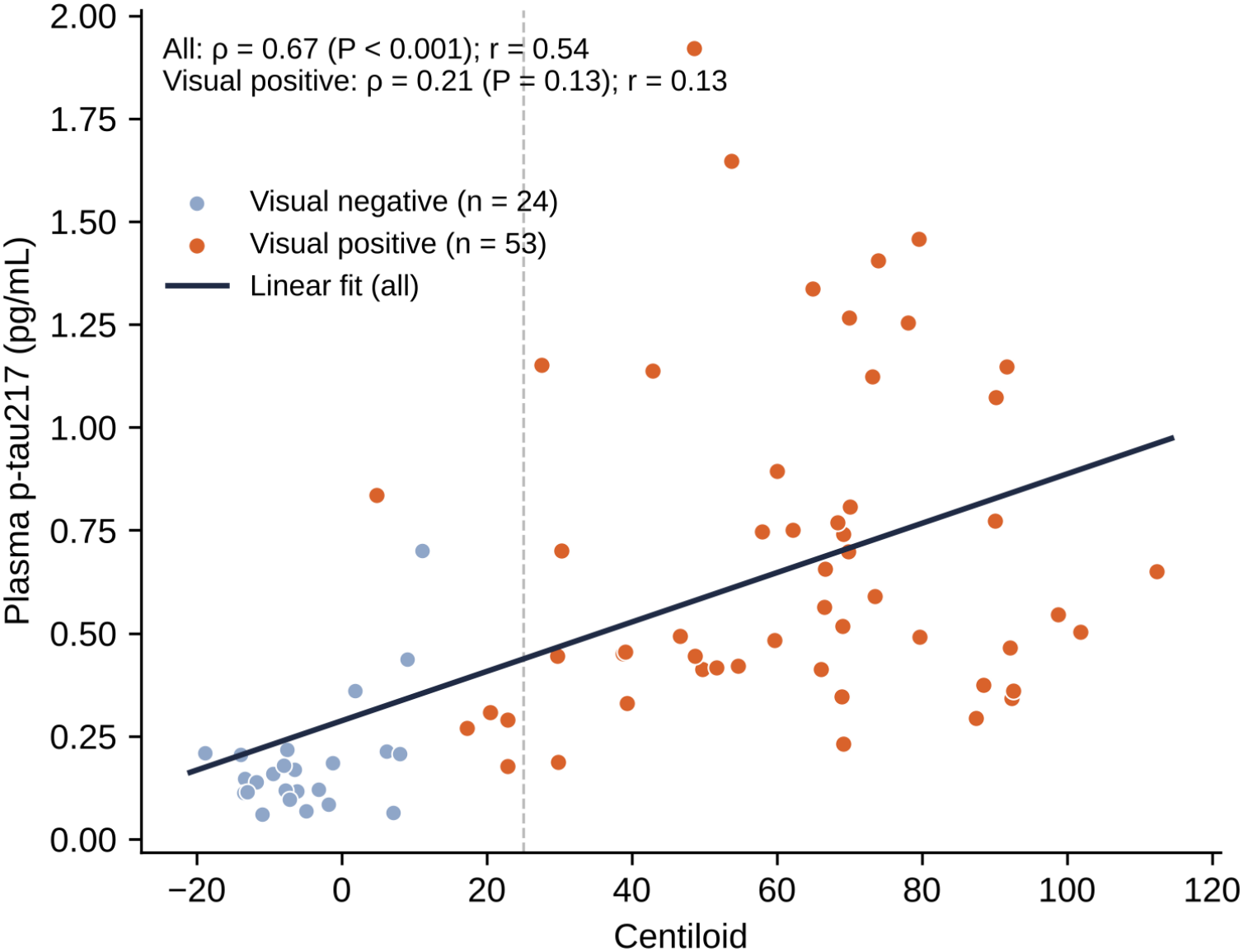
Relationship between Centiloid and plasma p-tau217 (n = 77). The line indicates the linear fit across all participants. Correlation coefficients: ρ, Spearman; r, Pearson. Among visual-read positive participants, p-tau217 was not significantly correlated with Centiloid and varied widely at similar amyloid levels. The dashed line indicates Centiloid 25.

### 3.6 APOE

In 37 visual-read positive patients with known APOE genotype, median p-tau217 was 0.49 pg/mL in 22 ε4 carriers and 0.65 pg/mL in 15 non-carriers, and the difference was not significant (p = 0.68) (Figure 7); given the sample size, this does not exclude an effect of APOE. The weaker correlation with Centiloid among ε4 carriers seen in our initial analysis (n = 57) may have been driven by the small number of amyloid-negative carriers. APOE genotype was unavailable in 29 of 77 patients, and only one of the 48 genotyped patients was an ε4 carrier with a negative visual read.

**Figure 7.**
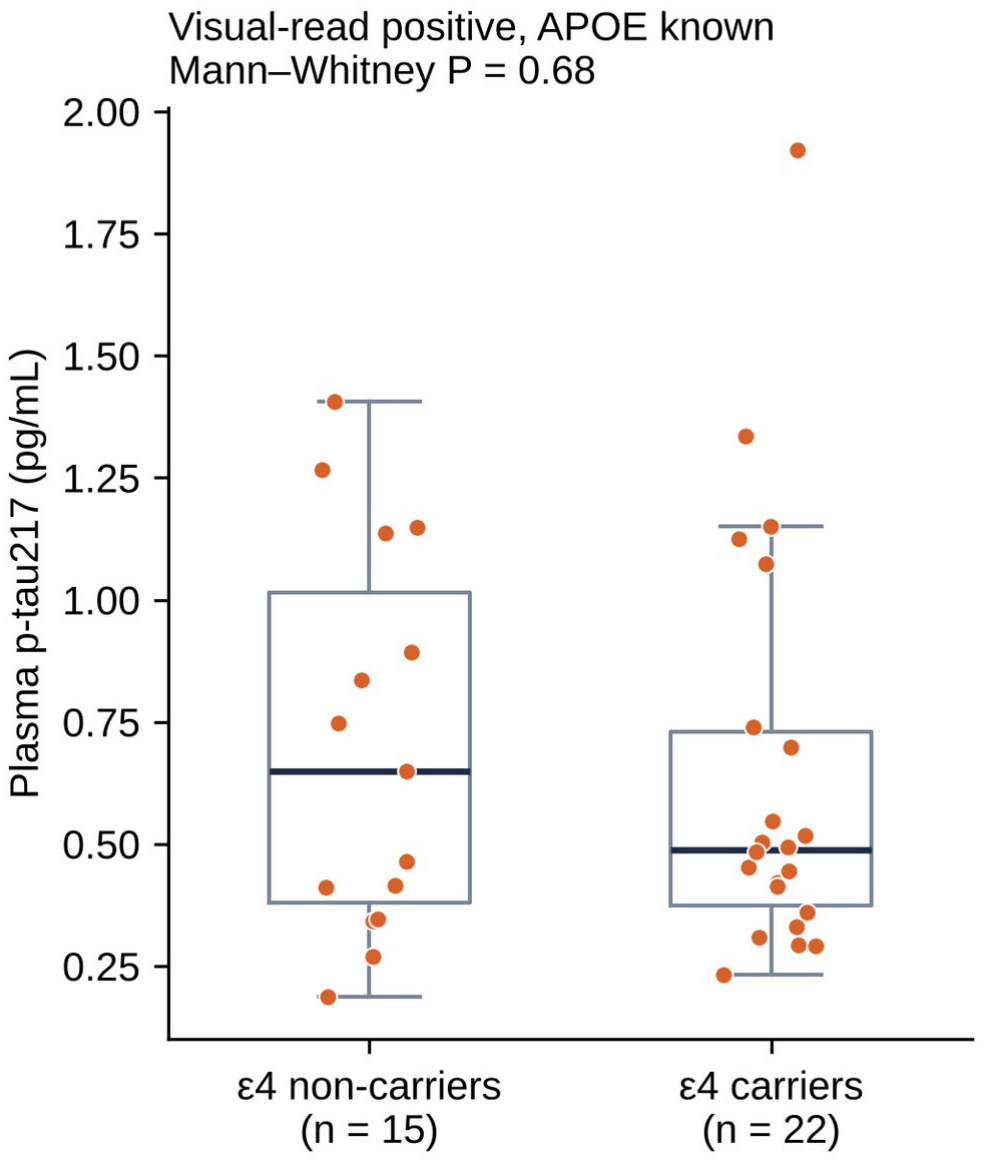
Plasma p-tau217 by APOE ε4 carrier status in visual-read positive participants with known APOE genotype (n = 37). Boxes indicate median and interquartile range; whiskers extend to 1.5 × interquartile range.

### 3.7 Residual and response to anti-amyloid therapy (exploratory analysis)

In 11 treated patients, baseline Centiloid was not correlated with ΔMMSE (r −0.14, 95% CI −0.68 to 0.50) or ΔADAS-Cog (r 0.33, −0.34 to 0.78) at approximately 1 year. In contrast, the baseline residual correlated with ΔMMSE (r −0.90, 95% CI −0.97 to −0.65) and ΔADAS-Cog (r 0.66, 0.10 to 0.90; p = 0.028): the larger the residual, the greater the cognitive decline despite treatment (Figure 8). In sensitivity analyses, the association with ΔMMSE was robust (Spearman ρ −0.80, p = 0.003; leave-one-out range of r −0.96 to −0.78; excluding case C, r −0.78, p = 0.007), whereas the association with ΔADAS-Cog depended on case C (Spearman ρ 0.42, p = 0.20; leave-one-out range of r 0.26 to 0.77; excluding case C, r 0.26, p = 0.48). Because all treated patients were amyloid positive, raw p-tau217 correlated to a similar degree (ΔMMSE r −0.90, 95% CI −0.97 to −0.65; ΔADAS-Cog r 0.74, 0.25 to 0.93).

**Figure 8.**
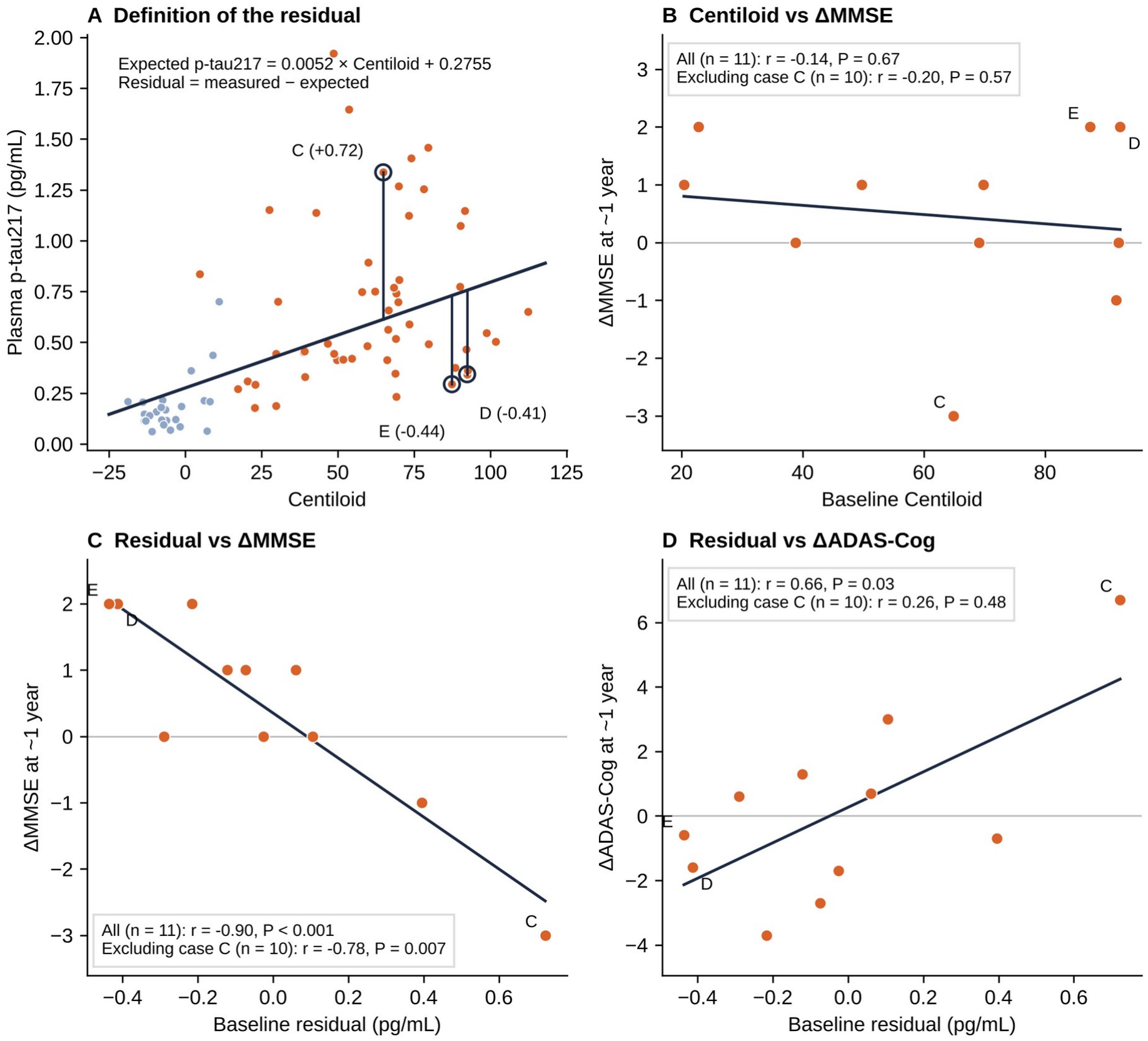
The residual of p-tau217 relative to Centiloid and cognitive change under anti-amyloid therapy. (A) The residual was defined as measured p-tau217 minus the value expected from Centiloid, using a regression equation derived from the first 54 patients enrolled in this cohort (all included in the present analysis). Vertical segments illustrate the residuals of representative cases C, D and E. (B–D) In 11 treated patients (lecanemab 10, donanemab 1), baseline Centiloid was not associated with the change in MMSE at approximately 1 year (B). The baseline residual was associated with the change in MMSE, including after exclusion of case C (C); the association with the change in ADAS-Cog was in the same direction but was not maintained after exclusion of case C (D). Each panel shows Pearson’s r for all 11 patients and for the 10 patients excluding case C. Case C: Centiloid 64.9, residual +0.72; case D: Centiloid 92.4, residual −0.41; case E: Centiloid 87.4, residual −0.44.

Among the representative cases marked in Figure 8, case C had a moderate amyloid burden but a large residual (+0.72) and declined during treatment (ΔMMSE −3). Cases D and E had high amyloid burden but negative residuals and remained stable or improved over 1 year (case C: Centiloid 64.9, p-tau217 1.34 pg/mL, ΔADAS-Cog +6.7; case D: Centiloid 92.4, p-tau217 0.34 pg/mL, residual −0.41, ΔMMSE +2, ΔADAS-Cog −1.6; case E: Centiloid 87.4, p-tau217 0.29 pg/mL, residual −0.44, ΔMMSE +2, ΔADAS-Cog −0.6).

### 3.8 p-tau217 after amyloid removal

In six patients with PET and p-tau217 before and after treatment, Centiloid fell below 25 in all. p-tau217 decreased by 18–68%, and remained at or above 0.22 pg/mL in five of six patients (post-treatment 0.19–0.74 pg/mL) (Figure 9). Post-treatment sampling occurred approximately 1–2 years after treatment initiation and varied between patients.

**Figure 9.**
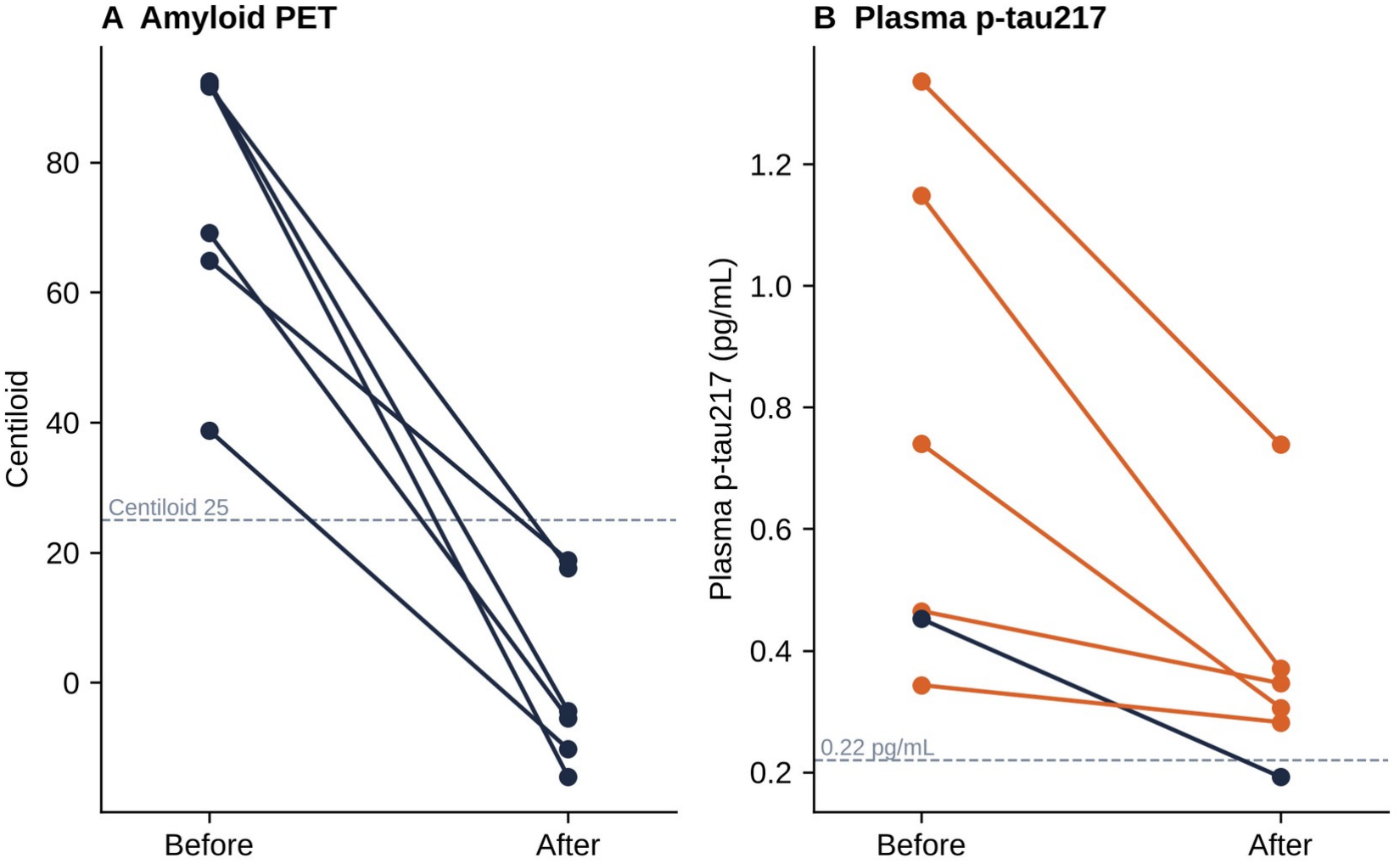
Centiloid and plasma p-tau217 before and after anti-amyloid therapy (n = 6; lecanemab 5, donanemab 1). (A) Centiloid fell below 25 in all six patients. (B) Plasma p-tau217 decreased by 18–68%, but remained at or above 0.22 pg/mL (the lower cut-off of Palmqvist et al.) in five of six patients (orange lines). Post-treatment sampling was performed approximately 1–2 years after treatment initiation.

## 4. Discussion

This study had two main findings. First, published two-cutoff schemes for plasma p-tau217 performed well when applied without modification to consecutive patients in Japanese clinical practice. Second, the component of p-tau217 not explained by amyloid burden (the residual) is a candidate index of the transition from amyloid to tau pathology and may be associated with cognitive trajectories during anti-amyloid therapy.

### 4.1 Choosing between published cut-offs in practice

The Palmqvist cut-offs, derived against CSF in European cohorts, and the Ishiguro cut-offs, derived against PET in Japanese memory clinics, both achieved 93–95% accuracy outside the intermediate zone. They differ mainly in the position of the lower cut-off, which trades fewer intermediate results against no missed cases.

The Palmqvist cut-offs may suit specialist clinics where PET capacity is limited and candidates need to be triaged efficiently, whereas the Ishiguro cut-offs may suit screening or primary care, where safe rule-out is the priority. If treatment eligibility can in future be confirmed by blood alone, 80–90% of PET scans in our population could be avoided.

However, the amyloid positivity rate in this cohort was high (69%). In lower-prevalence populations, NPV will be higher and PPV lower. In addition, few patients were ruled out by the Ishiguro lower cut-off because many visual-read negative patients had p-tau217 between 0.13 and 0.22 pg/mL. In older real-world populations, p-tau217 in amyloid-negative individuals may run somewhat higher.

### 4.2 p-tau217 reflects parenchymal AD pathology

In case A, p-tau217 and the visual read were positive although Centiloid was in the negative range. In case B, Centiloid was elevated by vascular amyloid, whereas p-tau217 was much lower than expected for that Centiloid (residual −0.23 pg/mL), although not clearly negative (intermediate by the Palmqvist scheme and just above the Ishiguro upper cut-off). p-tau217 may therefore reflect parenchymal AD pathology more closely than quantitative PET values.

### 4.3 Variation at similar amyloid burden, and the residual

Among amyloid-positive patients, p-tau217 was essentially uncorrelated with Centiloid (consistent with a previous report in amyloid-positive patients [12]), and this variation was not explained by APOE. Differences in p-tau217 among amyloid-positive patients are therefore determined by factors other than amyloid burden. Previous studies have reported that p-tau217 correlates with tau PET in amyloid-positive patients [12] and that the residual correlates with tau PET [14]. On the other hand, the correlation between p-tau217 and tau PET has been reported to be absent in early disease and to strengthen in later stages [11], and what determines differences in p-tau217 among amyloid-positive patients remains unresolved.

We hypothesise that p-tau217 consists of a component linked to amyloid (T1) and a component not explained by amyloid, and that the latter carries T2-like information on disease stage and tau progression. The persistence of p-tau217 at or above 0.22 pg/mL in most patients after amyloid removal is consistent with, but does not establish, the presence of a component not directly explained by fibrillar amyloid burden; a Centiloid below 25 does not mean complete amyloid removal, and diagnostic cut-offs may not apply after treatment. Amyloid is thought to drive the spread of tau pathology, with p-tau217 mediating this process [11]. From this perspective, p-tau217 above the level expected for the amyloid burden — the residual — indicates how far amyloid pathology has progressed towards tau pathology. The residual is an attempt to extract a T2-like component from p-tau217, which is classified as a T1 marker, by using amyloid PET, and we propose it as an “amyloid-to-tau transition index”. Among patients with similar amyloid burden, those with a larger residual are likely to be further along the transition to tau pathology.

That the residual correlates with tau PET has been shown in an analysis using amyloid PET SUVR [14]. The present study extends this by defining the residual with Centiloid, relating it to the response to anti-amyloid therapy, and positioning it as an index of the transition from amyloid to tau pathology.

### 4.4 Residual and cognitive trajectories during anti-amyloid therapy

Baseline amyloid burden did not predict cognitive change during treatment, whereas the residual correlated with the change in MMSE at 1 year; the association with ADAS-Cog was in the same direction but depended on a single case. In TRAILBLAZER-ALZ 2, the effect of donanemab was greater in patients with less tau pathology [15]. Patients whose p-tau217 decreased substantially during lecanemab treatment have also been reported to have a more favourable course [16]. Read through the transition-index framework, patients with a small residual are at an earlier stage of the amyloid-to-tau transition, at which amyloid removal is more likely to be effective, whereas patients with a large residual already have more widespread tau pathology, at which amyloid removal alone is less able to halt progression. The residual can thus be viewed as an attempt to estimate the extent of this transition before treatment, without tau PET, using only tests already obtained for eligibility assessment. In the absence of an untreated control group, however, we cannot distinguish whether the residual is a prognostic marker of cognitive decline or a predictive marker of the therapeutic benefit of anti-amyloid treatment.

However, all treated patients were amyloid positive, and raw p-tau217 correlated to a similar degree. The residual is raw p-tau217 minus the part expected from Centiloid; among amyloid-positive patients, Centiloid and p-tau217 were essentially uncorrelated, and the variation in the subtracted term (SD 0.13 pg/mL) was smaller than that in raw p-tau217 (0.40 pg/mL). Consequently, in amyloid-positive patients the residual and the raw value carry almost the same information (r = 0.95 among the 53 positive patients). The two diverge when raw values are similar but amyloid burden differs: at the same p-tau217 of 0.6 pg/mL, the residual is negative (−0.14) at Centiloid 90 and positive (+0.12) at Centiloid 40. Whether the residual adds information beyond the raw value can be tested by asking whether adding Centiloid to a model that already includes raw p-tau217 improves prediction (i.e., whether the Centiloid coefficient is negative). This test requires a larger cohort with a wide range of amyloid burden.

### 4.5 Limitations

- This was a single-centre study with a small sample; in particular, only 11 patients were treated, and these results are exploratory.
- The residual equation was derived from the first 54 patients of this cohort, all of whom are included in the analysis, and has not been validated in an independent cohort.
- Correspondence with tau PET, CSF or T2 biomarkers was not examined. Interpreting the residual as an amyloid-to-tau transition index is a hypothesis that requires direct comparison with tau PET.
- APOE genotype was unavailable for some patients, and clinical diagnoses and staging (e.g. MCI or dementia) were not systematically recorded.
- There was no untreated control group, several correlations were examined without correction for multiple comparisons, and treated patients with 1-year follow-up may not be representative of all treated patients. The timing of post-treatment sampling also varied.
- The results are based on the Lumipulse assay.

### 4.6 Conclusions

Published two-cutoff schemes for plasma p-tau217 can be applied as they stand in Japanese clinical practice, and the choice between them can be based on whether fewer intermediate results or no missed cases is the priority. Furthermore, the residual — the component of p-tau217 not explained by amyloid burden, obtained only from tests already performed for treatment eligibility — was associated with the change in MMSE during anti-amyloid therapy, whereas baseline amyloid burden was not. The residual is therefore a candidate index of the transition from amyloid to tau pathology that warrants validation in larger cohorts with tau PET and untreated controls. p-tau217 may serve not only to show whether amyloid is present, but also how far the disease has progressed.

## Declarations

### Ethics approval and consent to participate

This study was approved by the Ethics Committee of Iseikai International General Hospital (approval number 2024-004). Written informed consent was obtained from all participants.

### Data availability

De-identified data are available from the corresponding author on reasonable request.

### Prior presentation

Part of this work was presented at Symposium 8 of the joint meeting of the 45th Annual Meeting of the Japan Society for Dementia Research and the 41st Annual Meeting of the Japanese Psychogeriatric Society (Tsukuba, Japan, 13 November 2026).

### Use of AI

A generative AI system (Claude, Anthropic) was used to write and run analysis code and to assist with drafting and translation. All analyses and text were checked by the authors, who take full responsibility for the content.

### Author contributions

TK: conceptualization, methodology, investigation, formal analysis, writing – original draft. TN and AKu: conceptualization, interpretation of data, writing – review and editing. TT: conceptualization, supervision, writing – review and editing. AO and KN: investigation (plasma p-tau217 measurement on Lumipulse), writing – review and editing. MU, KT, YO, YN, SS, AKd, HK, KS, AOt, SI, MY, SO, AM, HKa and KH: investigation (data collection), writing – review and editing. All authors approved the final manuscript.

### Version history

Version 2 (December 2026): Figure 8B was redrawn because the statistics box obscured the data point for case C (data and statistics unchanged); the description of case B was revised to state its p-tau217 value relative to each published cut-off and to its Centiloid-expected value; one author name was updated (Maiko T. Uemura).

## Acknowledgements

We thank the patients and their families for participating in this study, and the staff of the memory clinic, the PET centre and the clinical laboratory for their assistance.

## Figures and Tables

Beyond amyloid positivity: validation of published plasma p-tau217 cut-offs and the residual of p-tau217 relative to amyloid PET in a real-world memory clinic cohort

